# Neurobiological profiles of cortical thickness alterations across psychiatric disorders

**DOI:** 10.64898/2026.12.08.26369986

**Authors:** Pascal Grumbach, Leon D. Lotter, Milenko Kujovic, Eva Meisenzahl, Simon B. Eickhoff, Leonhard Schilbach, Juergen Dukart

## Abstract

Cortical alterations are shared across psychiatric disorders, but their underlying neurobiology remains poorly understood. Identifying cross-disorder neurobiological profiles may help contextualize shared cortical alterations. We analyzed ENIGMA-derived meta-analytic cortical thickness maps across 10 psychiatric disorders, comprising >18,000 patients and >22,000 controls, assessing spatial co-localization with neurobiological maps spanning neurotransmitter systems, synaptic markers, neuronal and glial cell-types, and mitochondrial features. To determine whether similarities in these profiles organize disorders into transdiagnostic groups, we clustered disorders based on their neurobiological co-localization profiles. Hierarchical clustering identified two robust clusters: attention-deficit/hyperactivity disorder, anorexia nervosa, major depressive disorder and schizotypy formed one cluster, whereas autism spectrum disorder, bipolar disorder, conduct disorder, clinical high-risk for psychosis, obsessive-compulsive disorder and schizophrenia formed the other. The clusters exhibited distinct neurobiological co-localization profiles, with stronger mitochondrial associations in the first cluster and stronger serotonergic associations in the second. Based on cell-type maps alone, autism spectrum disorder and obsessive-compulsive disorder were separated in a third cluster, whereas neurotransmitter maps largely recapitulated the two-cluster solution. These findings demonstrate that cortical alterations across psychiatric disorders are associated with partially overlapping neurobiological architectures that do not simply recapitulate diagnostic boundaries or cortical similarity. Neurobiological profiles may therefore help characterize shared and distinct biological dimensions of underlying pathomechanisms and could inform future studies of biological stratification.

## 1. Introduction

Psychiatric disorders are highly prevalent and impose a substantial and growing burden on healthcare systems and societies (1,2). The biological mechanisms underlying these conditions remain poorly understood, limiting diagnostic precision and the development of targeted therapeutic interventions (3).

Magnetic resonance imaging (MRI) is a powerful, non-invasive method for characterizing brain structural alterations in psychiatric disorders. Large-scale studies from the ENIGMA consortium have shown robust alterations in structural MRI measures, including cortical thickness (CT), across multiple disorders (4). CT quantifies the distance between the white matter surface and the pial surface of the cerebral cortex and reflects a combination of cellular and molecular tissue properties (5). Although CT represents a robust imaging phenotype and has shown advantages in imaging genetics studies compared to other modalities (6,7), large-scale investigations across psychiatric disorders have revealed substantial overlap in regional alterations (8–10), dimensional relationships with transdiagnostic symptoms (11), and developmental trajectories (12,13).

These findings have contributed to a shift away from investigating disorder-specific biomarkers toward transdiagnostic and dimensional models of psychiatric disorders (14,15). They also challenge traditional diagnostic boundaries defined by the *Diagnostic and Statistical Manual of Mental Disorders* (fifth edition; DSM-5) (16), suggesting that symptom-based diagnostic categories may not represent biologically distinct entities but rather reflect overlapping neurobiological substrates (17). However, CT alterations alone provide limited insight into potential underlying neurobiological mechanisms (18,19).

A possible way to address this is by spatially co-localizing MRI-derived alterations with nuclear imaging-derived maps of distinct neurobiological tissue properties (20,21). Such multimodal approaches can add biological meaning to otherwise non-specific MRI alterations (22). Recent work has shown that cortical alterations in psychiatric disorders spatially co-localize with neurotransmitter distributions (23–25), and that disorder-specific neurobiological profiles show reproducibility across large independent datasets (26). Such analyses may help identify shared and distinct neurobiological signatures, thereby advancing the mechanistic understanding of psychiatric disorders.

Using ENIGMA-derived CT maps, Hansen et al. (2022) (27) found that cortical alterations across psychiatric disorders align more strongly with local molecular gradients than with global connectomic vulnerability. However, gradient-based approaches do not identify which specific molecular features underlie the observed co–localizations, so the contributions of individual neurotransmitter systems and cell-types to cross-disorder neurobiological profiles remain uncertain.

Here, we adopt a cross-disorder approach to characterize the neurobiological architecture underlying cortical alterations across ten psychiatric disorders from the ENIGMA toolbox. Specifically, we 1. delineate disorder-specific neurobiological profiles by mapping CT alterations onto 54 neurotransmitter and (sub-)cellular tissue maps; 2. quantify cross-disorder similarity by clustering the neurobiological similarity profiles; and 3. use leave-one-out analyses to identify the neurobiological maps driving pairwise disorder as well as within-cluster similarity.

## 2. Materials and methods

### Cortical thickness maps

We extracted spatial meta-analytical maps of CT alterations from the ENIGMA toolbox (https://github.com/MICA-MNI/ENIGMA) for attention-deficit/hyperactivity disorder (ADHD), autism spectrum disorder (ASD), anorexia nervosa (AN), conduct disorder (CD), major depressive disorder (MDD), obsessive-compulsive disorder (OCD), schizophrenia (SCZ), bipolar disorder (BD), clinical high-risk state for psychosis (CHR-P), and schizotypy (SCHZTY). For simplicity, we refer to these as “disorder” maps. In total, meta-analytical CT maps comprised 18,687 patients across these ten disorders and 22,598 controls (see Supplementary Table 1 for the ENIGMA CT maps used in the analysis). Where age-stratified maps were available, analyses were restricted to adults, although the CT maps for ASD, AN, CD, CHR-P, SCZ, and SCHZTY also included participants younger than 18 years (Table 1).

**Table 1.** Sociodemographic data.

| **Disorders** | **N (cases)** | **N (controls)** | **Age range (years)** |
|---|---|---|---|
| ADHD | 733 | 539 | 22-63 |
| AN | 685 | 963 | 15-27 |
| ASD | 1571 | 1651 | 2-64 |
| BD | 1837 | 2582 | ≥ 25 |
| CD | 1185 | 1253 | 7-21 |
| CHR-P | 1792 | 1377 | 9-39 |
| MDD | 1911 | 7663 | ≥ 22 |
| OCD | 1495 | 1472 | ≥ 18 |
| SCZ | 4474 | 5098 | 10-87 |
| SCHZTY | 3004 | - | 12-68 |

Summary of included participants for each meta-analytical cortical thickness contrast from the ENIGMA toolbox. Abbreviations: ADHD, attention-deficit/hyperactivity disorder; AN, anorexia nervosa; ASD, autism spectrum disorder; BD, bipolar disorder; CD, conduct disorder; CHR-P, clinical high-risk for psychosis; MDD, major depressive disorder; OCD, obsessive-compulsive disorder; SCZ, schizophrenia; SCHZTY, schizotypy.

ENIGMA uses the cortical Desikan-Killiany atlas with 68 parcels, and map values are z-scored Cohen’s *d* effect sizes of CT alterations in patients versus controls (except for the SCHZTY map, which provides Pearson’s *r* coefficients). The ENIGMA consortium relies on standardized processing pipelines, so that the meta-analytical CT maps are comparable. Further details on processing protocols and sociodemographic data are available in the original ENIGMA publications and supplements.

### Co-localization with molecular properties

The JuSpace toolbox (v2.1) was used for all co-localization analyses (20). Distribution of molecular properties was derived from positron emission and single photon emission computer tomography (PET, SPECT) from independent healthy volunteer populations. Neurotransmitter maps were available for serotonergic (5-HT_1A_, 5-HT_1B_, 5-HT_2A_, 5-HT_4_, 5-HT_6_, SERT), dopaminergic (D_1_, D_2_, DAT, fluorodopa [FDOPA]) and cholinergic systems (M1, A4B2, vesicular acetylcholine transporter [VAChT]), gamma-aminobutyric acid type A (GABA_A_), ionotropic N-methyl-D-aspartate (NMDA) and metabotropic glutamate receptors (mGluR5), μ-opioid (MOR), κ-opioid (KOR) and cannabinoid receptors (CB1), as well as the norepinephrine transporter (NET). Furthermore, we included maps for synaptic vesicle protein 2A (SV2A), cyclooxygenase 1 (COX1), vesicular monoamine transporter 2 (VMAT2), translocator protein (TSPO), histone deacetylases (HDAC), cerebral blood flow (CBF), and cerebral metabolic rate of glucose (CMRglu).

Cell type data included in the JuSpace toolbox were downloaded from the Allen Brain Institute and processed with the settings described in Lotter et al. (2024) (28). Cell maps were available for glial cells (astrocytes [astro], microglia [micro], oligodendrocytes [oligo], oligodendrocyte progenitor cells [OPC], endothelial cells [endo]), excitatory (Ex1-8) and inhibitory neurons (In1-8). Cell type maps for mitochondria properties were extracted from Mosharov et al. (2025) (29) and included Complex1-NADH (M-Complex1), Complex2-SDH (M-Complex2), Complex4-COX (M-Complex4), tissue density (M-TD), respiratory capacity (M-RC) and tissue respiratory capacity (M-TRC) (see Supplementary Table 2 for characteristics of all nuclear imaging-derived maps).

The JuSpace workflow assessed whether disorder-related CT alterations spatially align with neurotransmitter and cell-type maps by correlating all available PET/SPECT maps with ENIGMA meta-analytical CT maps. Co-localization analyses used the Desikan-Killiany cortical atlas. Exact permutation-based *p*-values were calculated by comparing observed correlations with those from permuted PET maps with preserved spatial autocorrelation. For an overview of the methodological workflow, see Figure 1.

**Figure 1.**
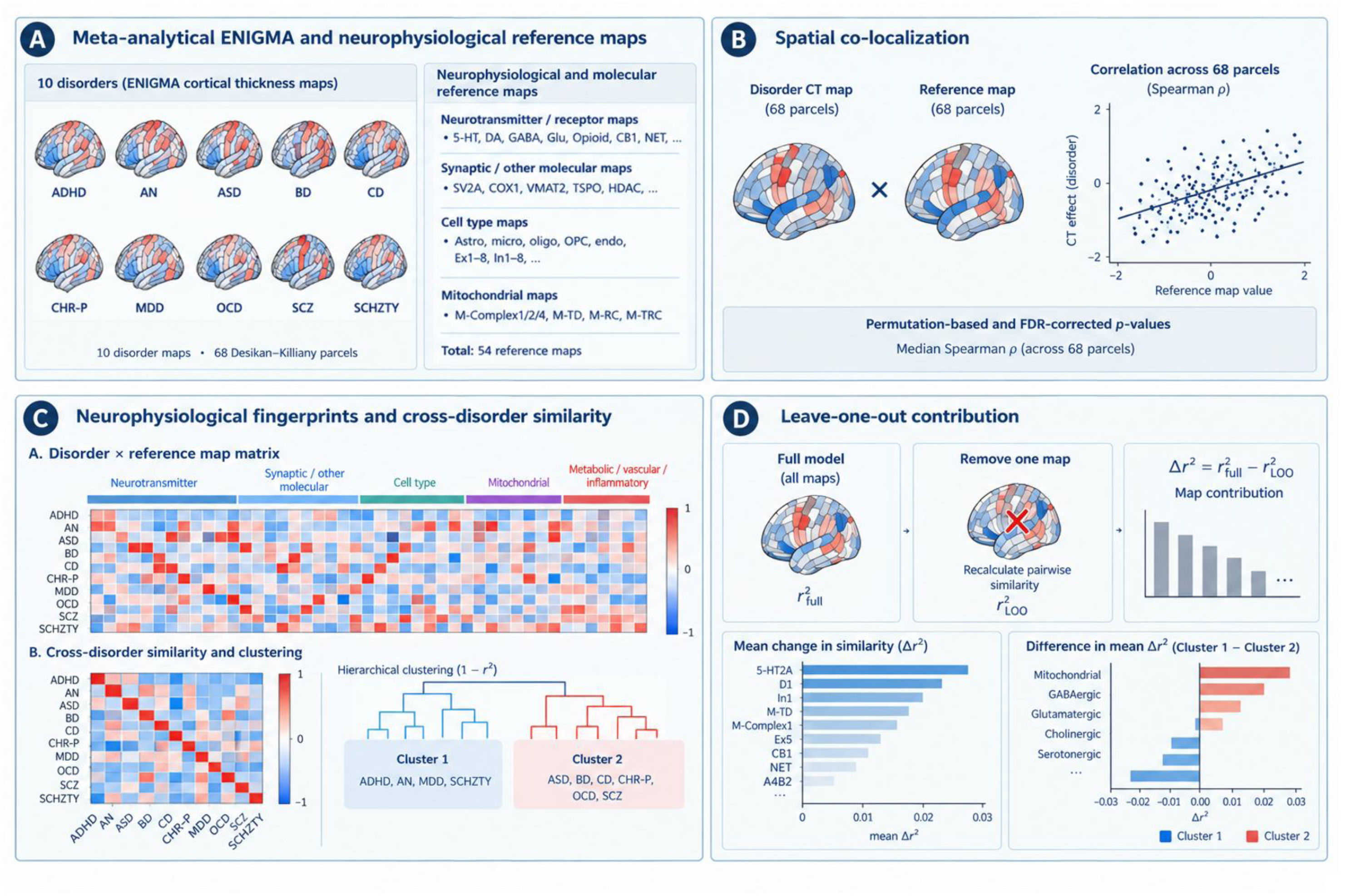
Methodological overview of transdiagnostic spatial-colocalizations of ENIGMA-derived cortical thickness alterations with neurobiological maps. (A) Input data comprising meta-analytical cortical thickness (CT) maps from 10 psychiatric and related conditions derived from the ENIGMA consortium and neurobiological reference maps representing neurotransmitter and receptor systems, synaptic properties, cell-types, and mitochondrial features. CT maps represent z-scored Cohen’s *d* effect sizes across 68 cortical parcels defined by the Desikan–Killiany atlas. (B) Spatial co-localization of disorder-related CT alterations with neurobiological reference maps. Spearman’s rank correlations (*ρ*) were calculated across the 68 cortical parcels for each disorder–reference map pair. Statistical significance was assessed using permutation-based *p*-values, followed by false discovery rate (FDR) correction. Disorder-specific neurobiological profiles were derived from the median Spearman correlations across reference maps and Fisher z-transformed for subsequent analyses. (C) Neurobiological profiles and cross-disorder similarity. The upper heatmap displays disorder-specific associations with individual neurobiological maps. The lower heatmap represents pairwise cross-disorder similarity, quantified using Pearson correlations between Fisher z-transformed profiles. Hierarchical clustering was performed using a distance measure defined as 1 – *r*^2^. The optimal number of clusters was evaluated using the silhouette criterion, and clustering robustness was assessed using *k*-medoids. (D) Leave-one-out (LOO) analyses to quantify the contributions of individual neurobiological maps to cross-disorder similarity. For each iteration, one reference map was excluded, pairwise similarity was recalculated, and the change in explained variance was computed as Δ*r*^2^ = *r*^2^_*full*_ – *r*^2^_*LOO*_. Mean Δ*r*^2^ values were calculated across disorder pairs within each cluster to quantify map-specific contributions to within-cluster similarity. The lower-left panel displays mean Δ*r*^2^ values for individual maps. The lower-right panel shows the difference in mean Δ*r*^2^ between clusters (cluster 1 − cluster 2) for the respective biological systems. Positive values indicate a greater contribution in cluster 1, whereas negative values indicate a greater contribution in cluster 2. Abbreviations: ADHD, attention-deficit/hyperactivity disorder; AN, anorexia nervosa; ASD, autism spectrum disorder; BD, bipolar disorder; CD, conduct disorder; CHR-P, clinical high-risk for psychosis; MDD, major depressive disorder; OCD, obsessive-compulsive disorder; SCZ, schizophrenia; SCHZTY, schizotypy.

### Statistical analyses

We computed disorder-specific neurobiological profiles by calculating Spearman correlations between each ENIGMA disorder contrast and all nuclear imaging maps. Correlations were FDR-corrected using the Benjamini-Hochberg procedure (30) and Fisher z-transformed (31) before we computed a cross-disorder similarity matrix using Pearson’s correlation.

To test for the presence of a clustering structure, we performed hierarchical clustering using average linkage and a distance matrix defined as 1−*r*^2^ derived from the cross-disorder similarity matrix. This approach was chosen to assess whether disorders show comparable strengths of association with the same neurobiological reference maps, irrespective of whether these associations are positive or negative. Accordingly, the resulting clusters reflect similarities in the magnitude of neurobiological associations rather than concordance in their direction. The optimal number of clusters was determined using the silhouette criterion. Analyses were repeated separately for neurotransmitter and cell-type maps to assess consistency across modalities. In a sensitivity analysis, we repeated the clustering with *k*-medoids based on the same distance matrix and computed the adjusted rand index (ARI) to compare both clustering approaches.

Next, we used a leave-one-out (LOO) analysis to determine whether the observed similarities between disorders were broadly supported by multiple neurobiological maps or predominantly driven by individual maps or biological systems. Specifically, we quantified the contribution of each map to both pairwise disorder similarity and within-cluster similarity. For each iteration, one map was removed, pairwise similarities were recomputed, and the change relative to the full model was calculated as

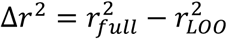

where *r^2^_full_* denotes the explained variance computed using all maps and *r^2^_LOO_* after excluding a given map. Δ*r*^2^ was used to estimate each map’s influence on pairwise similarity, and mean values across disorder pairs within the previously identified clusters were used to determine the maps most strongly driving within-cluster similarity. A positive Δ*r*^2^ means that removing a map decrease *r*^2^_*LOO*_ so that its removal weakens the overall similarity. In case of negative Δ*r*^2^ values, removing the map increases *r*^2^_*LOO*_ and its exclusion leads to increasing similarity. To assess contributions at the level of broader biological systems, we additionally quantified family-level contributions by iteratively removing all maps within each biological system, recomputing cross-disorder similarity, and calculating the mean absolute change in pairwise similarity. This analysis identified biological systems whose inclusion had the greatest overall influence on the observed within-cluster similarity.

## 3. Results

### Cross-disorder neurobiological profiles underlying CT alterations

Spatial co-localization analyses revealed partially overlapping but also distinct neurobiological profiles of CT alterations across psychiatric disorders (Figure 2). Among neurotransmitter maps, serotonergic maps showed the broadest pattern of significant co-localization, with associations across five disorders, followed by GABAergic (3 disorders), endorphins (3 disorders), and dopaminergic maps (2 disorders) (Figure 2A). At the disorder level, MDD exhibited the most extensive neurotransmitter-related profile (5 significant maps), followed by BD (4 maps) and AN (4 maps) (Figure 2A). The strongest positive co-localizations were observed for SERT in AN (*ρ* = .66, *p*-FDR = .019) and BD (*ρ* = .61, *p*-FDR = .019), whereas the strongest negative association was observed between MDD-related CT alterations and GABA_A_ receptor maps (*ρ* = -.65, *p*-FDR = .019) (Figure 2B). No significant neurotransmitter-related co-localizations were detected for CD, CHR-P, OCD, or SCHZTY.

**Figure 2.**
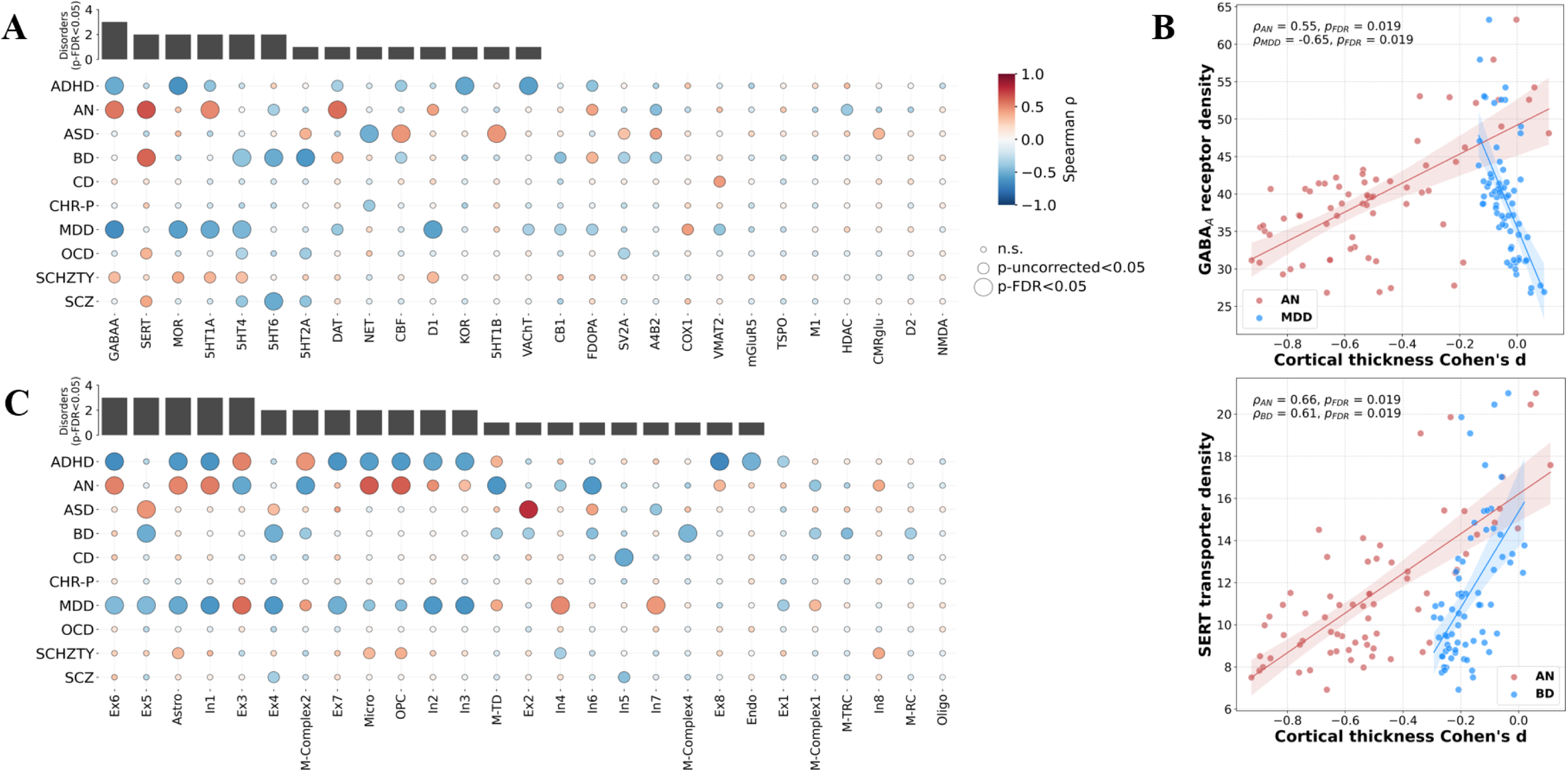
Spatial co-localization of cortical thickness abnormalities with molecular maps across psychiatric disorders. The figure shows disorder-specific associations between cortical thickness abnormalities and molecular maps. (A) Neurotransmitter maps. (B) Representative scatterplots showing cortical thickness alterations (Cohen *d* relative to healthy controls) across Desikan-Killiany atlas parcels plotted against receptor density within the corresponding parcels. (C) Neuronal, glial, and mitochondrial maps. Dot color indicates the strength and direction of spatial co-localization (Spearman *ρ*). Dot size indicates statistical significance: small, not significant (n.s.); medium, nominal significance (*p*-uncorrected < .05); large, false discovery rate (FDR)-corrected significance (*p*-FDR < .05). The bar plots summarize the number of FDR-significant co-localizations for each molecular map. Abbreviations: ADHD, attention-deficit/hyperactivity disorder; AN, anorexia nervosa; ASD, autism spectrum disorder; BD, bipolar disorder; CD, conduct disorder; CHR-P, clinical high-risk for psychosis; MDD, major depressive disorder; OCD, obsessive-compulsive disorder; SCZ, schizophrenia; SCHZTY, schizotypy.

Cell-type maps revealed a similarly heterogeneous but more extensive pattern of significant co-localizations across disorders (Figure 2C). Excitatory (15 maps across 5 disorders) and inhibitory neuronal maps (11 maps across 4 disorders) showed the broadest pattern of significant maps, followed by glial (8 maps across 3 disorders) and mitochondrial maps (4 maps across 3 disorders). At the disorder level, ADHD showed the most extensive cellular profile (12 maps), followed by MDD (11 maps) and AN (9 maps). The strongest positive co-localizations involved excitatory cell maps in ASD (Ex2: *ρ* = .77, *p*-FDR = .019) and glial cell maps in AN (Micro: *ρ* = .64, *p*-FDR = .019; OPC: *ρ* = .63, *p*-FDR = .019), whereas the strongest negative associations were observed between ADHD-related CT alterations and excitatory neuronal cell maps (Ex8: *ρ* = -.67, *p*-FDR = .019; Ex6: *ρ* = -.65, *p*-FDR = .019). No significant cell-type co-localizations were detected for CHR-P, OCD, SCHZTY, or SCZ. Detailed results, including individual maps, correlation coefficients, and FDR-corrected *p*-values, are provided in Supplementary Table 1.

Given that CT alterations in AN may partly reflect the effects of undernutrition rather than disorder-related neurobiology, we additionally compared neurobiological profiles between individuals with acute AN (acAN) and partially weight-restored AN (pwrAN). Neurotransmitter-related co-localizations were more pronounced in pwrAN, including additional cholinergic and dopaminergic associations. In contrast, metabolic and cellular co-localizations were more prominent in acAN, consistent with state-dependent effects of undernutrition superimposed on a more persistent neurotransmitter pattern (Supplementary Figure 1; Supplementary Table 3).

### Cross-disorder similarity matrix based on neurobiological profiles

Cross-disorder correlation analyses of Fisher z-transformed neurobiological profiles revealed several significant associations (Figure 3A). The strongest significant positive associations were observed between BD and SCZ (*r* = .84, *p* < .0001), ADHD and MDD (*r* = .81, *p* < .0001), and AN and SCHZTY (*r* = .77, *p* < .0001). Strong negative correlations were observed between MDD and SCHZTY (*r* = -.87, *p* < .0001), AN and MDD (*r* = -.74, *p* < .0001), and ADHD and AN (*r* = -.73, *p* < .0001). Across all 45 disorder pairs, neurobiological profiles showed a mean absolute correlation of |*r*| = 0.381 (SD = 0.257) and a mean *r^2^*= 0.215 (SD = 0.222). See Supplementary Table 4 for detailed results of pairwise associations.

**Figure 3.**
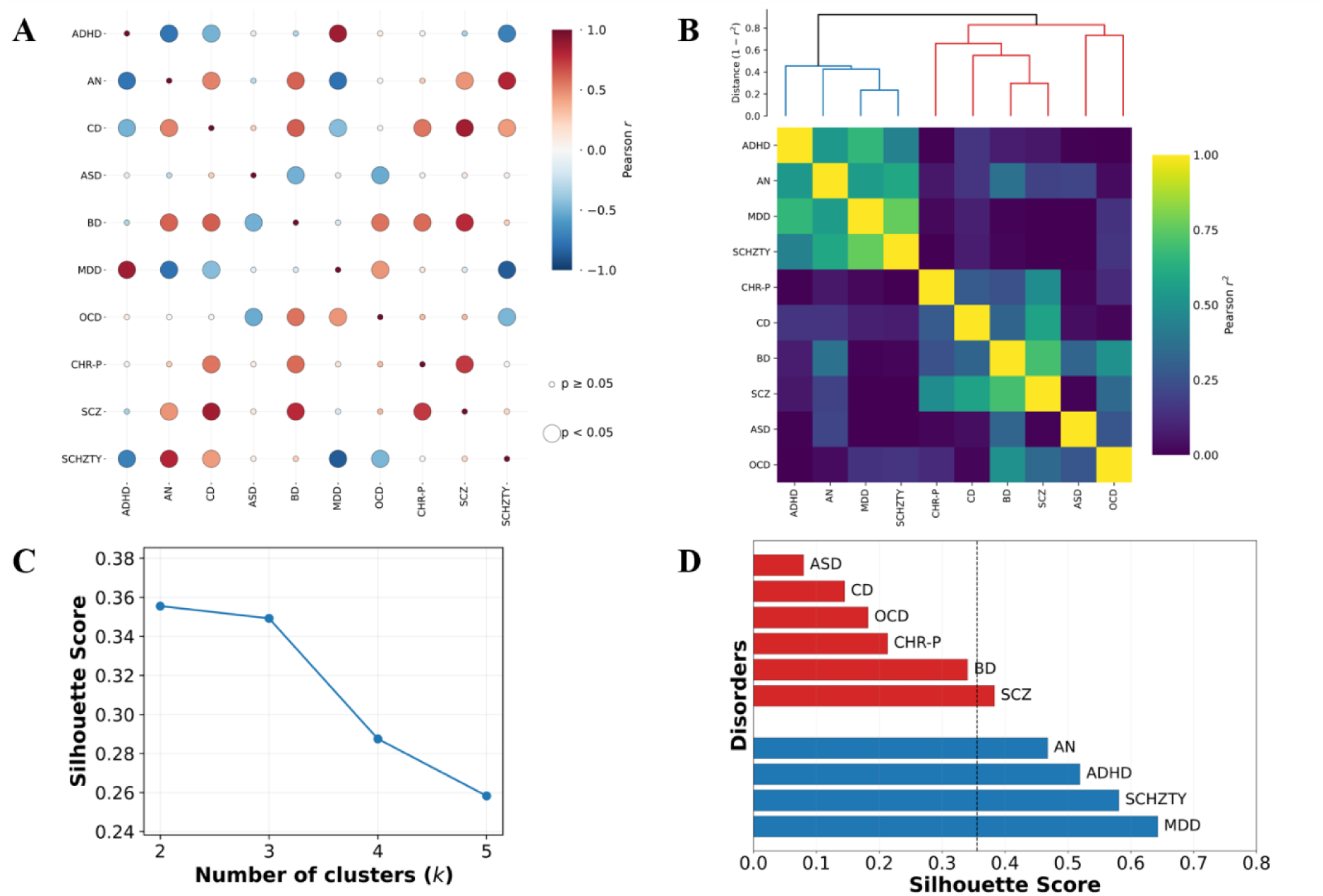
Cross-disorder similarity matrix and hierarchical clustering based on neurobiological profiles. (A) Dot plot showing the cross-disorder similarity matrix based on Fisher z transformed co-localization profiles. Dot color indicates the strength and direction of the pairwise association (Pearson *r*). Dot size indicates statistical significance: small, not significant (*p* ≥ .05); large, significant (*p* < .05). (B) Heatmap showing pairwise squared Pearson correlation coefficients (*r*^2^) between disorder-specific neurobiological profiles. Higher *r*^2^ values indicate stronger similarity between profiles, irrespective of the direction of the underlying correlations. Hierarchical clustering was performed using average linkage and a distance measure of 1-*r*^2^. Dendrograms illustrate the resulting clustering, with branch colors indicating cluster membership. (C) Silhouette analysis for *k* = 2 to 5 clusters. (D) Silhouette score for each disorder. The dashed line indicates the mean silhouette score (*mean silhouette* = 0.36). Abbreviations: ADHD, attention-deficit/hyperactivity disorder; AN, anorexia nervosa; ASD, autism spectrum disorder; BD, bipolar disorder; CD, conduct disorder; CHR-P, clinical high-risk for psychosis; MDD, major depressive disorder; OCD, obsessive-compulsive disorder; SCZ, schizophrenia; SCHZTY, schizotypy.

### Clustering of disorders

Hierarchical clustering was performed based on a distance matrix defined as 1 – *r*^2^. Silhouette analysis supported a two-cluster solution (*silhouette score* = 0.36), with a comparable fit for a three-cluster solution (*silhouette score* = 0.35) (Figure 3B, 3C). The two-cluster solution comprised ADHD, AN, MDD, and SCHZTY in cluster 1, and ASD, BD, CD, CHR-P, OCD, and SCZ in cluster 2. ASD, CD, OCD, and CHR-P showed weak cluster cohesion, whereas AN, ADHD, SCHZTY, and MDD showed above average cluster cohesion (Figure 3D). A *k*-medoids robustness analysis reproduced this cluster structure (ARI = 1) (see Supplementary Table 5 for details). Neurobiological profiles showed a mean absolute correlation of |*r*| = 0.766 (SD = 0.073) or a mean *r^2^* = 0.590 (SD = 0.112) in cluster 1, and mean |*r*| = 0.478 (SD = 0.244) or mean *r^2^* = 0.284 (SD = 0.218) in cluster 2.

Exploratory analyses indicated that the three-cluster solution was primarily supported by cell-type maps, whereas neurotransmitter maps largely recapitulated the two-cluster structure (see Supplementary Figure 2).

Applying the same hierarchical clustering approach to Cohen’s *d* effect sizes of CT alterations across the 68 cortical parcels within the Desikan-Killiany atlas revealed a distinct clustering structure, yielding four clusters and a relatively low silhouette score (0.10), indicative of weak cluster separation (see Supplementary Figure 3, Supplementary Table 6).

### Maps that drive pairwise and within-cluster similarity

LOO analyses identified the molecular maps that contributed most to the similarity of neurobiological profiles between disorder pairs within each cluster. As a general trend, similarity within cluster 1 was most strongly driven by excitatory (Ex3), inhibitory (In4, In1), mitochondrial (M-Complex2, M-TD, M-Complex1), and glial cell (Astro, OPC, Micro) as well as GABA_A_ receptor maps (Figure 4A). In contrast, exclusion of In8, KOR, Ex4, serotonergic maps (SERT, 5-HT_2A_) and Endo glial cell maps increased overall similarity. In ADHD and SCHZTY, for example, exclusion of Ex3 and M-Complex2 reduced similarity of the neurobiological profiles, whereas exclusion of In8 and KOR increased similarity.

**Figure 4.**
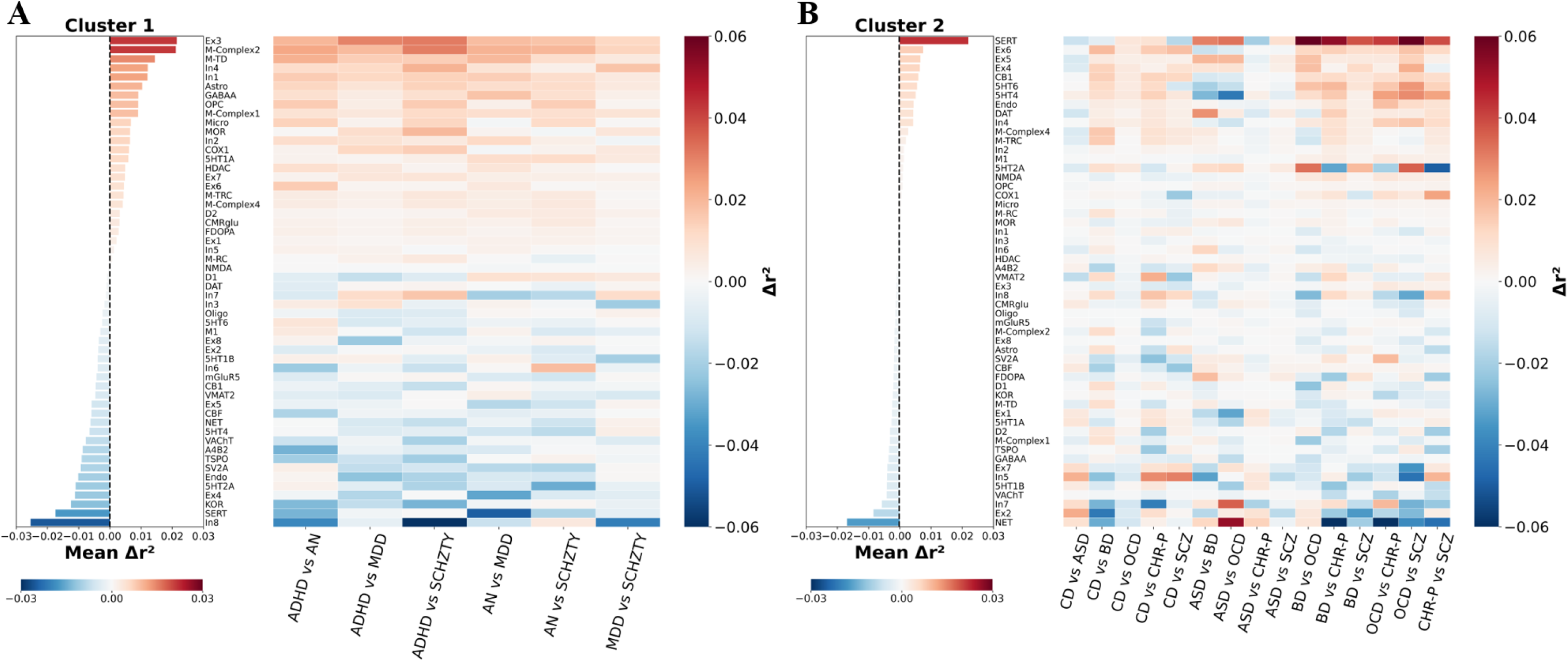
Leave-one-out analyses of neurobiological maps contributing to pairwise and within-cluster similarity. (A) Heatmap of pairwise Δ*r*^2^ between disorders within cluster 1, alongside a horizontal bar plot showing the mean Δ*r*^2^ for each neurobiological map across all disorder pairs. Δ*r*^2^ was obtained from a leave-one-out (LOO) analysis with Δ*r*^2^ = *r*^2^_*full*_ – *r*^2^_*LOO*_ in which individual maps were removed iteratively, and cross-disorder similarity was recomputed. (B) Heatmap and bar plot analogous to panel A for cluster 2. Abbreviations: ADHD, attention-deficit/hyperactivity disorder; AN, anorexia nervosa; ASD, autism spectrum disorder; BD, bipolar disorder; CD, conduct disorder; CHR-P, clinical high-risk for psychosis; MDD, major depressive disorder; OCD, obsessive-compulsive disorder; SCZ, schizophrenia; SCHZTY, schizotypy.

In cluster 2, overall similarity was most strongly driven by serotonergic (SERT, 5-HT_6_, 5-HT_4_) and excitatory cell maps (Ex6, Ex5, Ex4), as well as CB1 receptors. In contrast, exclusion of NET, Ex2, In7, and VAChT increased mean Δ*r*^2^ (Figure 4B). Noteworthy, exclusion of 5-HT_2A_ maps had a strong but varied influence on pairwise similarity across BD, OCD, CHR-P and SCZ. Similarity between CHR-P and SCZ, for example, decreased when removing SERT or COX1 maps, and increased when removing 5-HT_2A_ and NET maps. For detailed results, see Supplementary Table 7.

LOO analyses revealed a pronounced cluster-specific contribution of mitochondrial maps, with their inclusion being associated with greater neurobiological similarity among disorders in cluster 1 relative to cluster 2 (Figure 5). Conversely, serotonin maps showed a stronger positive contribution to neurobiological similarity in cluster 2 relative to cluster 1 (see eTable6 for details).

**Figure 5.**
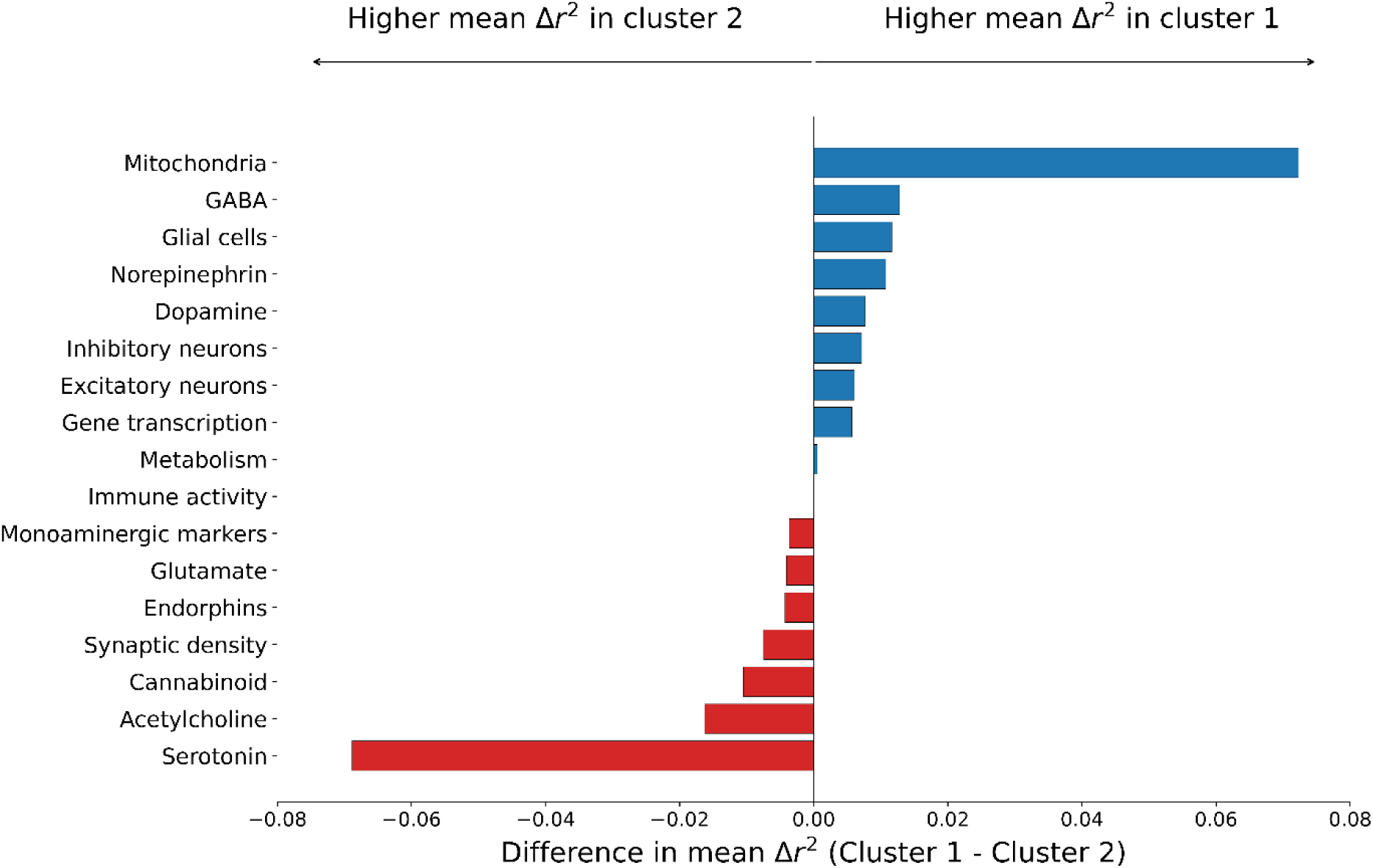
Between-cluster differences in changes in cluster-profile similarity following biological family exclusion. Values represent the relative change in mean Δ*r*^2^ following the simultaneous exclusion of all maps within each biological family, calculated separately across all pairs in a cluster. For each family, the plotted difference was calculated as the mean Δ*r*^2^ in cluster 1 minus the mean Δr^2^ in cluster 2, where Δr^2^ = *r*^2^_*full*_ – *r*^2^_*family removed*_. Positive values (blue) indicate a larger mean Δ*r*^2^ in cluster 1 relative to cluster 2, whereas negative values (red) indicate a larger mean Δ*r*^2^ in cluster 2 relative to cluster 1. Arrows indicate the direction of the between-cluster difference.

## 4. Discussion

Here, we characterize neurobiological profiles associated with meta-analytic cortical alterations across ten psychiatric disorders. Integration of neurobiological maps spanning neurotransmitter systems, neuronal and glial cell types, and mitochondrial features revealed shared and disorder-specific biological architectures underlying cortical alterations. Based on these neurobiological profiles, we identify two robust clusters comprising ADHD, AN, MDD, and SCHZTY in cluster 1 and ASD, BD, CD, CHR-P, OCD, and SCZ in cluster 2.

The identified transdiagnostic neurobiological profiles span multiple neurotransmitter systems. Significant co-localizations were observed across GABAergic, monoaminergic, opioidergic, and cholinergic systems (Figure 2A). The frequent significant associations with serotonergic maps across AN, ASD, BD, MDD, and SCZ suggest that regional serotonergic architecture may represent a recurrent axis along which transdiagnostic cortical alterations are spatially organized. This interpretation is corroborated by the Cluster 2 profile, in which serotonergic maps, particularly the SERT and 5-HT_2A_ receptor maps, made a relatively strong contribution to within-cluster similarity, especially across BD, OCD, CHR-P, and SCZ (Figure 4B). The 5-HT_2A_ receptor is a major pharmacologic target of several antipsychotic medications, including risperidone and aripiprazole, which are frequently used in SCZ and BD and, in specific clinical contexts, for irritability associated with ASD and as augmentation treatment for OCD (32). Moreover, 5-HT_2A_ signaling has been implicated in active stress adaptation through modulation of neural plasticity, suggesting a potential transdiagnostic pathomechanism (33). Additionally, PET imaging studies have demonstrated altered SERT binding, the molecular target of selective serotonin reuptake inhibitors, across a wide range of psychiatric disorders, including MDD, SCZ, OCD, BD, ADHD, and AN (34). Our results are, therefore, consistent with prior work showing that shared cortical alterations across these psychiatric conditions were closely related to serotonergic and dopaminergic neurotransmitter distribution (35).

Beyond neurotransmitter systems, significant co-localizations were observed with multiple neuronal and glial cell maps (Figure 2C). These findings converge with Patel et al. (2021) (36), who identified a shared pattern of CT alterations across ASD, ADHD, MDD, OCD, BD and SCZ. This shared pattern was associated with regional gene expressions specific to CA1 pyramidal cells, astrocytes, and microglia. These cell-types showed broad and significant co-localizations across disorders in the present analyses. Astrocyte maps, for example, showed significant co-localizations with cortical alterations in ADHD, AN and MDD; microglia maps were significant in ADHD and AN. Excitatory and inhibitory neurons were significantly co-localized with cortical alterations in a wide range of disorders. Co-localizations with neuronal and glial cell-type maps point to a potential link between transdiagnostic cortical vulnerability and cellular processes involved in neuronal circuit organization, synaptic plasticity, and glia-mediated synaptic remodeling. Astrocytes contribute to synapse formation, maturation, and elimination, whereas microglia participate in activity-dependent synaptic remodeling and immune-related processes (37,38). Together with alterations in excitation and inhibition imbalances, these findings are consistent with the interpretation that transdiagnostic cortical alterations reflect the spatial organization of molecular systems involved in circuit development and maintenance (39). Consistently, cell-type related gene expression profiles in Patel et al. (2021) (36) clustered around prenatal neurodevelopmental and postnatal synaptic plasticity-related mechanisms. Together, this suggests that transdiagnostic cortical vulnerability may reflect the complex interaction of developmental and environmental processes rather than a single biological mechanism.

Across these neurobiological profiles we find a clustering structure that largely transcends diagnostic boundaries. A two-cluster solution provided the best fit, closely followed by a three-cluster solution. Cluster 1 (ADHD, AN, MDD, and SCHZTY) showed overall greater within-cluster similarity, more strongly driven by mitochondrial, GABAergic, and glial cell maps relative to cluster 2 (Figure 5). Notably, this cluster brought together MDD and ADHD, typically assigned to distinct internalizing and externalizing domains (40), whereas MDD and BD, both affective disorders, showed no significant correlation in their neurobiological profiles (Figure 3A). These findings suggest that shared neurobiological architectures may span relatively different clinical phenotypes. The inclusion of SCHZTY in cluster 1 was less expected: despite its similarity to SCZ in CT profiles (41), its neurobiological fingerprint clustered with ADHD, AN and MDD. Importantly, SCHZTY showed negative pairwise correlations with ADHD and MDD, indicating that cluster assignment reflected shared associations with the same biological systems, irrespective of directionality. Nevertheless, neurobiological similarity may not simply recapitulate CT similarity. These findings could be important for contextualizing the substantial overlap of cortical alterations across psychiatric disorder (8–10). However, this interpretation warrants caution, as subgroup analyses in AN indicate that part of this transdiagnostic similarity may reflect state-dependent effects.

Similarity in cluster 2 (ASD, BD, CD, CHR-P, OCD, and SCZ) was more heterogenous and overall more strongly driven by serotonergic, cholinergic and cannabinoid maps relative to cluster 1 (Figure 5). The strongest positive association was observed between SCZ and BD, consistent with evidence for substantial genetic overlap between these disorders, exceeding that observed between BD and MDD (9,42). This strong similarity is also consistent with the limited discriminability of SCZ and BD based on structural neuroimaging and with their partially overlapping clinical phenotypes and treatment approaches (43,44). This indicates that molecular similarity between SCZ and BD extends beyond genetic liability to shared molecular architectures associated with common cortical alterations. LOO analyses further identify SERT and 5-HT_2A_ maps as key contributors to the similarity between their neurobiological profiles (Figure 4B), which both represent important pharmacological targets (32).

Although CHR-P and SCZ showed highly similar neurobiological profiles (Figure 3A), we found no significant co-localization with individual maps in CHR-P and only one in SCZ. This absence of significant univariate associations does not imply a lack of neurobiological organization. Indeed, recent co-localization analyses in the ENIGMA CHR dataset linked cortical alterations in CHR-P and transition to psychosis with monoaminergic, GABAergic and glutamatergic systems (45), suggesting a multivariate architecture distributed across neurochemical systems. Consistent with this, serotonergic and COX1 maps contributed most strongly to CHR-P–SCZ similarity (Figure 3B), demonstrating that cortical vulnerability already observable during the CHR state may be embedded within a neurochemical architecture partly shared with manifest psychosis. By contrast, SCHZTY showed no significant similarity with SCZ, indicating that SCHZTY and CHR-P may reflect distinct biological pathways to, or dimensions of, psychosis vulnerability despite both being classified as psychosis-risk phenotypes (46).

Despite showing the largest effect sizes of CT alterations across psychiatric disorders (47), SCZ exhibited significant co-localization only with the 5-HT_6_ receptor. This limited finding may reflect biological heterogeneity, as machine-learning studies have identified distinct SCZ subtypes with potentially different aetiologies (48,49). Consistently, multiscale phenotyping linked heterogeneity in SCZ-related CT alterations to interindividual variation in cell-type-related gene expression, distinguishing neuronal/endothelial from glial/OPC subtypes (50). The broad age range of the SCZ cohort may have further contributed to heterogeneity. In line with this, analyses of the same ENIGMA dataset found that SCZ-related CT alterations were more strongly predicted by connectomic than molecular features (51).

Post-hoc analyses showed that neurotransmitter maps largely recapitulated the two-cluster organization, whereas cell-type maps accounted for the additional separation of ASD and OCD in a third cluster (eFigure2). This suggests that neurotransmitter architecture captures broad transdiagnostic dimensions of cortical organization, consistent with the frequent serotonergic co-localization across disorders. Cell-type features, in contrast, may provide finer-grained information that distinguishes disorders with otherwise similar neurotransmitter profiles. This interpretation aligns with transcriptomic evidence of shared gene-expression patterns across ASD, SCZ, MDD, and BD, alongside disorder-specific microglial and immune-related alterations (52), as well as findings linking broadly pleiotropic genetic variants to early-life neurobiological processes and more disorder-specific effects to distinct brain cell types (53). Similarly, postmortem studies have identified differential expression enriched in specific interneuron subtypes across MDD, BD and SCZ (54). Together, these findings support a complementary role of neurotransmitter and cell-type architecture in capturing shared and disorder-specific patterns of cortical organization.

ASD showed weak cluster assignment and limited similarity to the other disorders. ASD overlapped significantly with BD in cluster 2, driven by DAT and SERT maps, consistent with monoaminergic contributions to ASD-related CT differences (24,55). OCD showed similarity with BD, SCZ and MDD but no significant co-localizations, potentially reflecting its modest and heterogeneous CT alterations across age and clinical subgroups (56). Additionally, CT captures only part of OCD-related neuroanatomical alterations, which extend across cortico-striato-thalamo-cortical circuitry (57).

### Limitations

Several limitations should be considered with respect to interpretation of our findings. First, symptom-based DSM-5 diagnoses are highly heterogeneous: MDD, for example, can present in more than 1,000 symptom combinations (58). Biologically distinct subtypes may therefore obscure shared and disorder-specific neurobiological signatures in reclassification analyses (18,59). Second, age distributions differed across disorders (Table 1), ranging from early childhood to older adulthood for ASD, whereas the ADHD sample for example included only adults. Given marked lifespan changes in cortical structure and molecular organization (12,13,28), these differences may confound cross-disorder comparisons. Third, the absence of clinical data beyond diagnosis precluded assessment of whether the molecular clusters relate to symptom profiles, disease trajectories or treatment response. Finally, co-localization analyses are correlational and cannot establish causal links between molecular features and cortical alterations (19).

### Conclusions

In conclusion, neurobiological profiles reveal shared and distinct biological patterns across psychiatric disorders that extend beyond conventional diagnostic boundaries. These findings support dimensional models of psychopathology, in which disorders reflect heterogeneous manifestations of overlapping neurobiological architectures. The dissociation between neurobiological and cortical similarity may help contextualizing the substantial overlap in cortical alterations across disorders. Integrating neurobiological profiles with clinical dimensions and longitudinal outcomes will be essential to establish their potential for biological stratification and personalized treatment.

## Data Availability

We thank all study participants and scientists who agreed to share their data, making this research possible. Data were provided by the ENIGMA toolbox (https://github.com/MICA-MNI/ENIGMA).

https://doi.org/10.5281/zenodo.24986546

## Acknowledgements

We thank all study participants and scientists who agreed to share their data, making this research possible. Data were provided by the ENIGMA toolbox (https://github.com/MICA-MNI/ENIGMA). A full list of ENIGMA consortium current and past members can be found here http://enigma.ini.usc.edu/ongoing/members/. For a complete list of ENIGMA-related grant support please see here: http://enigma.ini.usc.edu/about-2/funding. LDL was supported by the Federal Ministry of Education and Research (BMBF) and the Max Planck Society (MPG), Germany. LDL, SBE and JD received support from the German Research Foundation (DFG; DU 2027/7-1 project number 549186835).

## Declaration of AI-assisted technologies in the manuscript preparation process

During the preparation of this work the authors used generative AI in order to refine schematic figures and copyedit the manuscript. After using this tool, the authors reviewed and edited the content as needed and take full responsibility for the content of the published article.

## Supplementary material

Supplementary information is available at MP’s website.

*Supplementary Information (Word document; .docx)* - This file contains the supplementary tables and figures referenced in the main text, providing additional methodological details and supporting results.

*Supplementary Data (Excel workbook; .xlsx)* - This file contains the data underlying the statistical analyses and figures reported in the manuscript.

